# Somatic *XBP1* variants and the XBP1s reading frame in B-cell acute lymphoblastic leukemia

**DOI:** 10.64898/2026.12.08.26369981

**Authors:** Hu Cang, Sha Sun

## Abstract

Normal cells activate *XBP1* when IRE1 excises 26 nucleotides from exon 4 to shift translation into the XBP1s transactivation frame, whereas somatic *XBP1* truncating and splice-region variants in B-cell acute lymphoblastic leukemia (B-ALL) are conventionally annotated as inactivating. Across harmonized leukemia and cancer catalogues, adjudicated B-ALL *XBP1* truncations uniformly spare the bZIP DNA-binding domain (0 of 18 before residue 160 versus 28 of 38 in comparators, *P* = 6.2 × 10^−8^), 10 of 10 B-ALL splice-region variants localize to the reading-frame-equivalent exon 4 (−146 nt, *P* = 3.1 × 10^−5^), and 14 of 17 (82%) exon-4 frameshifts enter the active XBP1s reading frame relative to the empirical childhood ALL background (55.5%, *P* = 0.020). Compatible carriers across MP2PRT-ALL, B/myeloid mixed-phenotype acute leukemia, and Burkitt lymphoma rank near the top of subtype-matched ER proteostasis scores and preferentially elevate XBP1s-favoured over ATF6-favoured transcriptional programs (+5.90 standardized units, zero exceedances in 200,000 permutations), nominating exon-4 *XBP1* alleles as candidate activating variants awaiting direct transcript, protein, and functional validation.

---

Normal cells switch the *XBP1* reading frame by excising 26 nucleotides from its RNA, whereas certain leukemia mutations may encode that downstream frame directly in DNA. Although frameshift and splice-site annotations are commonly treated as inactivating, blood cancers provide classic examples—such as *NPM1* exon-12 frameshifts in acute myeloid leukemia and *CALR* exon-9 frameshifts in myeloproliferative neoplasms—where shifting into a specific reading frame creates a functional C-terminal tail.^1,2^ During endoplasmic reticulum (ER) stress, IRE1-dependent *XBP1* splicing preserves the N-terminal bZIP DNA-binding domain while creating the transactivation domain of 376-residue XBP1s; the 261-residue unspliced isoform XBP1u participates in negative feedback.^3,4^

Inhibiting this IRE1 step has shown preclinical activity in pre-B acute lymphoblastic leukemia (ALL),^5^ whereas N-terminal and processing-defective *XBP1* mutations in multiple myeloma can cause loss of function and drug resistance.^6^ Yet Brady et al. flagged *XBP1* as a tumor suppressor in their pediatric ALL driver catalogue (Supplementary Table 6), and a 2025 ASH abstract linked *XBP1* frameshifts to a distinct B-cell ALL (B-ALL) expression cluster.^7,8^ We asked what these recurrent alleles could encode.

First, mutation positions pointed to coding alleles that preserve the DNA-binding domain (Fig. 1b). We combined *XBP1* calls across pediatric ALL catalogues, NCI Genomic Data Commons (GDC) projects and cBioPortal cohorts, harmonizing 439 source rows into 302 variant records, verifying lineage against source clinical tables and separating mixed-phenotype leukemia.^7,9–12^ In multiple myeloma, other tumors and cell lines, 28 of 38 truncations began before the exploratory residue-160 cutoff (26 upstream of or within the bZIP domain, residues ∼67–130, and two just past it at residues 136 and 146).

**Fig. 1.**
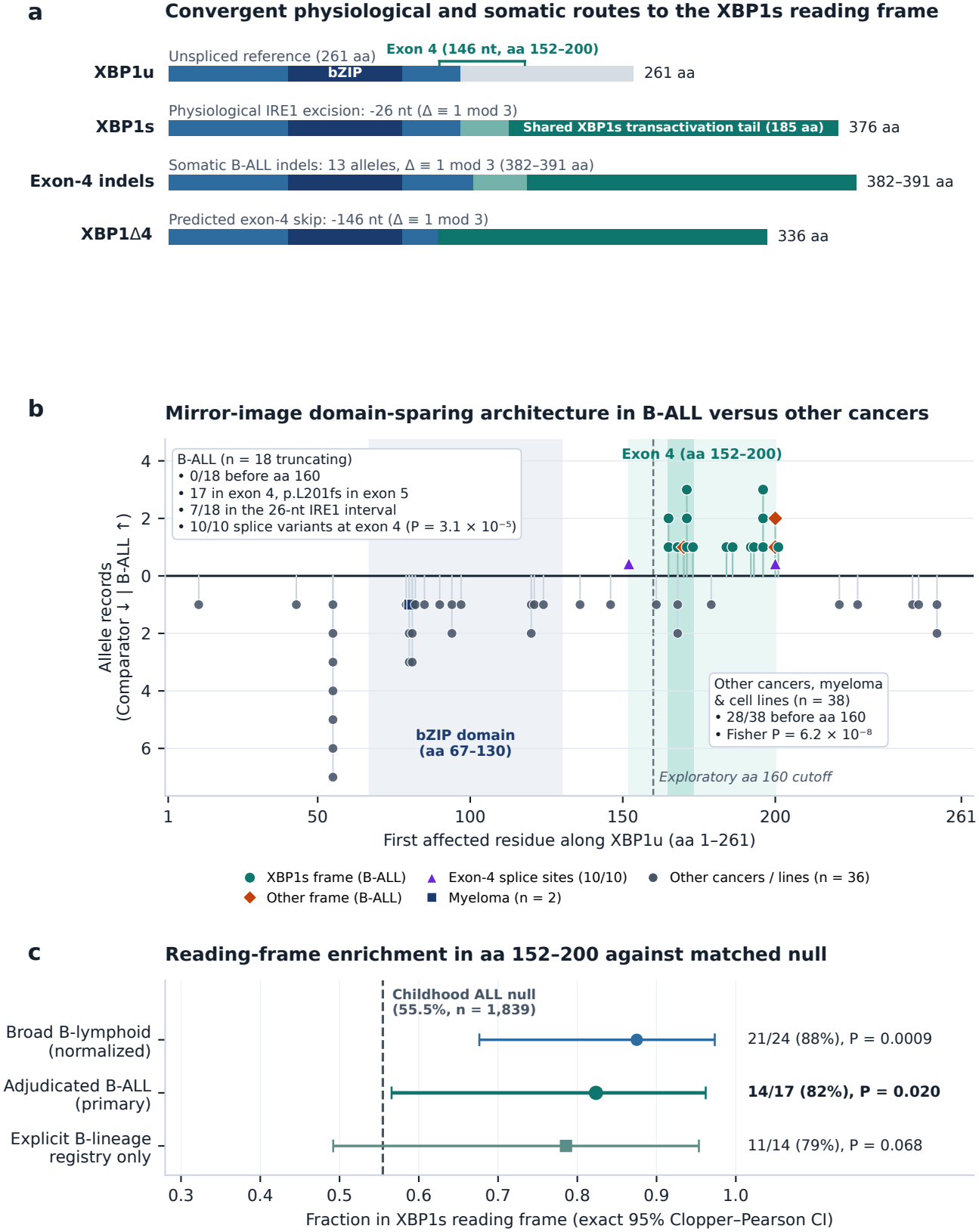
Domain-sparing locations and reading-frame predictions of somatic *XBP1* variants in B-ALL. **a** Schematic of unspliced XBP1u (261 aa), physiological IRE1-spliced XBP1s (376 aa; −26 nt, Δ ≡ 1 (mod 3)), predicted products of the 13 distinct B-ALL exon-4 indels in the active register (382–391 aa), and the conditional complete exon-4-skipping isoform (XBP1Δ4, 336 aa; −146 nt, Δ ≡ 1 (mod 3)). Navy marks the bZIP DNA-binding/dimerization region; teal highlights the shared 185-residue C-terminal transactivation tail of XBP1s and XBP1Δ4. **b** First affected residues in source-adjudicated B-ALL (above axis, *n* = 18) and myeloma, other tumors and cell lines (below axis, *n* = 38). The p.L201fs event lies in exon 5. The exploratory residue-160 cutoff separates 0 of 18 upstream calls from 28 of 38 in comparators (one-sided Fisher *P* = 6.2 × 10^−8^). Seven of 18 initiate within c.493–518 (darker teal strip). Purple triangles indicate exon-4 boundaries where 10 of 10 B-ALL splice-region variants localize versus 1 of 11 in comparators (*P* = 3.1 × 10^− 5^). **c** Proportion of coding frameshifts in residues 152–200 predicted to enter the XBP1s reading frame with exact 95% Clopper–Pearson confidence intervals and one-sided exact *P* values against the empirical non-*XBP1* childhood ALL background (55.5%, dashed line).

In source-adjudicated B-ALL, by contrast, none of 18 truncations began before residue 160 (one-sided Fisher *P* = 6.2 × 10^−8^); 17 began in exon 4 and one (p.L201fs) in exon 5. Seven of 18 initiated within c.493–518, the reference IRE1 excision interval, versus 2 of 26 in comparators (*P* = 0.016; repeat-shifted c.497–522 captured 6 of 18 versus 2 of 26, *P* = 0.039).

Second, coding indels and a modeled exon skip illustrate two routes to the XBP1s reading frame (Fig. 1a). Because codons are read in threes, IRE1’s 26-nucleotide excision gives the same downstream register as indels of net length +1, +4, −2 or −5 nucleotides (Δ mod 3 = 1). Complete skipping of the 146-nucleotide exon 4 would produce that same shift (−146 ≡ −26 ≡ 1 (mod 3)), predicting a 336-residue protein (XBP1Δ4) with the terminal 185 residues of XBP1s; an exon-4-skipped mouse XBP1 construct previously showed transactivation in MA104 reporter assays.^13^

Strikingly, all 10 B-ALL splice-region variants (including 5 of 5 canonical dinucleotides) mapped to exon 4, compared with 1 of 11 (0 of 7 canonical) in other cancers and cell lines (*P* = 3.1 × 10^−5^; canonical *P* = 0.0013; Fig. 1b and Supplementary Table S3). The actual splice products of these tumor alleles remain unresolved.

Third, 14 of 17 adjudicated B-ALL exon-4 frameshifts were predicted to enter the XBP1s frame (82%, 95% CI 57–96%, Fig. 1c). The empirical background was 1,020 of 1,839 non-*XBP1* childhood ALL frameshifts in GDC (55.5%, one-sided exact *P* = 0.020) and 792 of 1,422 in Brady B-lineage ALL (55.7%). Matching indel direction gave *P* = 0.037 (GDC) and *P* = 0.056 (Brady), explicit registry labels alone gave 11 of 14 (*P* = 0.068), and the source MP2PRT variant table gave 9 of 10 patients (*P* = 0.054 accounting for calls per person, event-level *P* = 0.107). The normalized broad B-lymphoid set gave 21 of 24 (*P* = 9.0 × 10^−4^; Supplementary Tables S1–S2). Reading-frame enrichment in B-ALL alone is therefore modest and sensitive to the null model, whereas bZIP sparing and exon-4 splice clustering are much stronger.

All 14 compatible coding events—comprising 13 distinct alleles across seven signed lengths—predicted proteins retaining the terminal 60 residues of XBP1s before IRE1 processing. If IRE1 could still cleave and ligate these transcripts, five edits would be excised to yield reference XBP1s and eight would remain to produce an alternate reading frame under both modeled cut placements, while one prediction depended on placement (Supplementary Section S3 and Supplementary Code).

Fourth, bulk tumor RNA showed higher expression of a 15-gene XBP1-associated ER proteostasis program in carriers (Fig. 2). In MP2PRT-ALL, the eight initially identified carriers ranked in the 98.8th–100th percentiles (ranks 1–16 of 1,271). Within clinical molecular subtypes, the six hyperdiploid carriers ranked 1, 2, 3, 4, 5 and 10 of 419, while the Down-syndrome-associated and B-other carriers ranked 1 of 18 and 1 of 24. Two additional carriers ascertained from the source variant table ranked 1 of 29 (*BCR::ABL1*-like) and 27 of 419 (hyperdiploid).

**Fig. 2.**
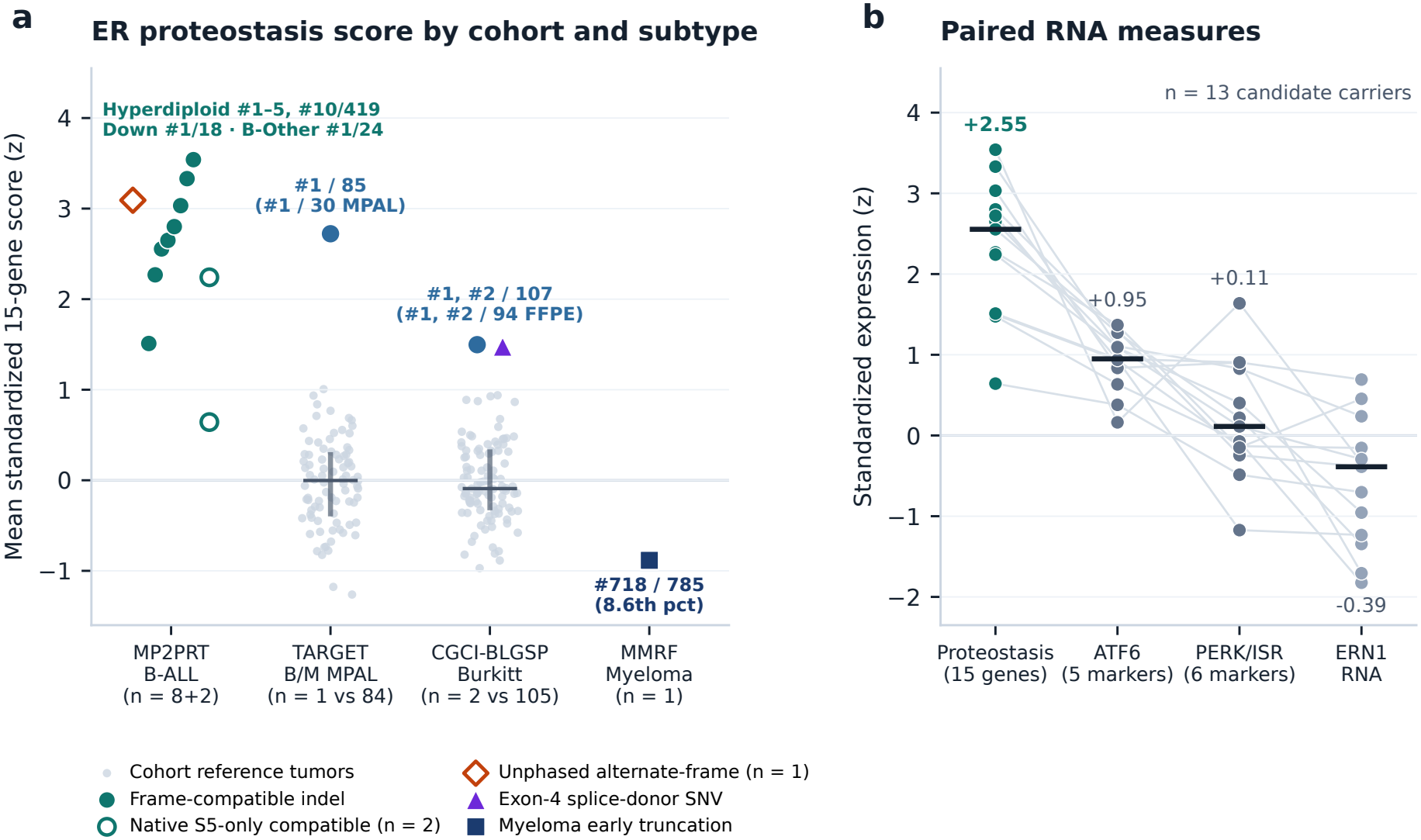
Tumor RNA expression in *XBP1* candidate carriers. **a** Mean standardized 15-gene XBP1-associated ER proteostasis scores (*z*) within matched technical and disease strata. Filled circles denote frame-compatible coding-indel carriers in MP2PRT-ALL (*n* = 8), TARGET B/myeloid MPAL (*n* = 1) and CGCI-BLGSP Burkitt lymphoma (*n* = 1). Open teal circles show two additional MP2PRT carriers from the source variant table. The purple triangle denotes a Burkitt splice-donor variant, the orange diamond marks the sample with two unphased alternate-frame calls, and the navy square marks the myeloma comparator. Gray marks show reference distributions in TARGET (*n* = 84) and CGCI-BLGSP (*n* = 105). **b** Paired measurements in all 13 candidates. Medians are +2.55 for the 15-gene program, +0.95 for the five ATF6-related markers, +0.11 for the six PERK/ISR markers and −0.39 for *ERN1* mRNA. Lines link the same patient and black bars mark medians.

Outside MP2PRT-ALL, a B/myeloid mixed-phenotype acute leukemia (MPAL) indel carrier ranked 1 of 30 subtype-matched cases, and two Burkitt candidates ranked 1 and 2 of 94 FFPE-matched cases.^12^ All three remained above the 98th percentile after other UPR marker adjustment (Supplementary Table S4), whereas an early-truncating myeloma comparator ranked at the 8.6th percentile (63.2nd after adjustment). Across all 13 candidates, the original program had a median mean gene *z* of +2.55 (Fig. 2b).

Because this 15-gene panel includes ATF6-responsive genes and *ERN1* RNA abundance leaves IRE1 enzymatic activity unresolved, we tested independently derived perturbation signatures^14^ in the ten MP2PRT candidates. Carriers showed a much larger shift for XBP1s-favoured (+7.01) than ATF6-favoured (+1.11) genes alongside elevated shared-response genes (+4.87; direct XBP1s-minus-ATF6 contrast +5.90 standardized-score units, zero exceedances in 200,000 subtype- and processing-matched permutations; Supplementary Section S4).

Two caveats bound these expression findings. First, one MP2PRT Down-syndrome-associated sample with an alternate-frame deletion (p.R170fs, −1 nt) also ranked 2 of 18 within subtype, and the source table records a second 11-nucleotide insertion (p.L169fs) in a separate assay. Each edit alone predicts an alternate-frame product (193 and 197 residues), whereas together in *cis* (+10 nt) they would predict a 388-residue XBP1s-tail protein; because phase is unknown, we retained individual-allele labels. Ordinary IRE1 splicing or altered XBP1u feedback could also contribute to a high score.

Second, the three outside-cohort RNA cases are B/myeloid MPAL and Burkitt lymphoma (two previously examined with a different exploratory score), leaving independent conventional B-ALL RNA replication open.

Together, these sequence predictions and downstream RNA associations nominate recurrent exon-4 *XBP1* alleles as candidate activating variants in B-ALL. More broadly, full-transcript translation clarifies what truncating and splice-site alleles can encode, and disease-matched indel spectra calibrate reading-frame bias. Therapeutically, if mutant alleles indeed produce active XBP1s-like protein independently of IRE1, pathway signaling could persist despite upstream IRE1 RNase blockade, motivating genotype-stratified studies of IRE1 inhibition.^5^ Allele-resolved RNA, mutant-specific protein detection and functional experiments are needed to establish which products are expressed in tumors, their transcriptional activities and their dependence on IRE1.

## Data Availability

This study re-analyzed openly available pediatric ALL variant and clinical tables, cBioPortal records, processed expression data, and open NCI Genomic Data Commons files. Source accessions and summary results are provided in the Supplementary Information. Controlled-access read-level splice-junction and allele-specific RNA data were not analyzed.

## Data availability

This study re-analyzed published pediatric ALL variant and clinical tables, cBioPortal records and NCI GDC projects (MP2PRT-ALL phs002005, TARGET-ALL-P2 phs000464, TARGET-ALL-P3, CGCI-BLGSP phs000527 and MMRF-COMMPASS phs000748). Source accessions, harmonization rules and summary results appear in the Supplementary Information below. Read-level splice-junction and allele-specific RNA data require controlled-access approval through the source repositories.

## Code availability

Custom Python code and aggregate summary tables are provided as Supplementary Code. The archive recomputes the main genetic tests and redraws both figures; upstream steps require the source datasets above.

## Acknowledgements

We thank the participants and families in the original cohorts and the investigators who made these datasets available. This work was supported by the National Human Genome Research Institute of the National Institutes of Health under award number R01HG014004.

## Author contributions

H.C. and S.S. conceived the study, interpreted the results and wrote the manuscript. H.C. performed the computational and statistical analyses.

## Competing interests

The authors declare no competing interests.

## Supplementary Information

Somatic *XBP1* variants and the XBP1s reading frame in B-cell acute lymphoblastic leukemia Hu Cang and Sha Sun

## S1. Cohorts, record harmonization and lineage verification

### Data sources

We combined somatic *XBP1* mutation calls from the pediatric ALL catalogue of Brady et al., NCI Genomic Data Commons (GDC) harmonized projects and cBioPortal studies, alongside multiple myeloma, non-lymphoid tumors and cancer cell lines as comparators. Disease-matched background frameshift spectra came from GDC childhood ALL projects (MP2PRT-ALL and TARGET-ALL) and, independently, from the Brady et al. B-lineage ALL coding indel catalogue. Bulk gene-level tumor RNA expression was analyzed across MP2PRT-ALL (Chang et al.), TARGET-ALL, CGCI-BLGSP (Burkitt lymphoma) and MMRF CoMMpass (multiple myeloma).

### Deduplication and lineage adjudication

Initial deduplication by participant identifier, protein change and signed indel length collapsed 439 source rows into 307 variant records, and normalizing GRCh37 and GRCh38 alleles in transcript orientation yielded 302 final records. The five additional duplicate records comprised two coding indels within the focal B-ALL window and three splice-region calls, while recurrent variants across unrelated patients were retained. In one of the two coding pairs, reconciling adjacent source anchors also removed a spurious early-stop projection.

The focal coding window (residues 152–200 of unspliced XBP1u) was recorded after exploratory work and before examining the expanded pool. Clinical verification against source studies identified one TARGET portal case as WHO B/myeloid mixed-phenotype acute leukemia (MPAL, Alexander et al.), which we analyzed separately, and confirmed three MP2PRT cases with incomplete portal tags as conventional B-ALL via the Chang et al. clinical supplement. Both source-adjudicated and registry-only results are listed in Table S1.

**Table S1.** Reading-frame enrichment across harmonization and lineage definitions. Denominators are deduplicated variant records. The top two rows use the overall GDC childhood ALL background (*p*_0_ = 0.5570, 1,031/1,851); harmonized rows use the non-*XBP1* GDC childhood ALL background (*p*_0_ = 0.5546, 1,020/1,839). All *P* values are one-sided exact binomial tails. In the primary 14/17 set, the 14 compatible events comprise 13 distinct alleles spanning seven signed lengths (*−*8, *−*5, +1, +4, +7, +16, +19 nt) across residues 165–196.

| Coding frameshifts in focal window (residues 152–200) | Patients | XBP1s frame | Share | Exact *P* |
|---|---|---|---|---|
| Initial B-ALL labels, protein-annotation key | 18 | 17/20 | 85.0% | 0.0059 |
| Nucleotide-normalized records, initial labels | 18 | 15/18 | 83.3% | 0.0139 |
| **Source-adjudicated B-ALL, MPAL excluded (primary)** | **17** | **14/17** | **82.4%** | **0.0202** |
| Explicit B-lineage registry metadata only | 14 | 11/14 | 78.6% | 0.0676 |
| Normalized broad B-lymphoid (incl. mature-B & heme panels) | 23 | 21/24 | 87.5% | 0.00090 |

### S2. Disease-matched indel baselines and Monte Carlo checks

### Empirical background for called frameshifts

A coding indel of signed length Δ = len(alt) − len(ref) enters the XBP1s frame when Δ mod 3 = 1, matching IRE1’s −26-nucleotide excision. Restricting to frameshifts excludes modulo-zero indels. Under equal frequencies the two remaining classes would each have probability one-half. Empirical frequencies depend on the disease, insertion/deletion spectrum and calling processes. In GDC childhood ALL, 1,020 of 1,839 non-*XBP1* frameshifts satisfy Δ mod 3 = 1 (*p*_0_ = 0.5546). In the Brady B-lineage ALL set, 792 of 1,422 are compatible (*p*_0_ = 0.5570). The corresponding insertion rates are 0.663 (GDC) and 0.682 (Brady), and the deletion rates are 0.292 and 0.327.

### Direction- and length-matched nulls

To adjust for unequal insertion and deletion frequencies, we computed exact Poisson-binomial tails assigning each observed *XBP1* indel its stratum-specific background rate by direction (insertion versus deletion) or absolute length bin (1, 2 or ≥ 3 nt), verified by 2,000,000 Monte Carlo draws (Table S2). Error bars in Fig. 1c show pointwise exact 95% Clopper–Pearson binomial intervals; local sequence repeat context and caller-specific ascertainment remain unmodeled.

**Table S2.** Exact and 2,000,000-draw Monte Carlo calibration under matched empirical backgrounds. Monte Carlo standard errors (MC s.e.) reflect numerical simulation precision rather than additional patients.

| Cohort subset and empirical null model | Observed | Expected | Exact *P* | MC *P* | MC s.e. |
|---|---|---|---|---|---|
| Adjudicated B-ALL, GDC non-*XBP1* pooled | 14/17 | 9.43 | 0.02022 | 0.02042 | 0.00010 |
| Adjudicated B-ALL, GDC non-*XBP1* indel direction | 14/17 | 10.16 | 0.03683 | 0.03671 | 0.00013 |
| Adjudicated B-ALL, GDC non-*XBP1* absolute length | 14/17 | 9.75 | 0.02468 | 0.02459 | 0.00011 |
| Adjudicated B-ALL, Brady B-lineage pooled | 14/17 | 9.47 | 0.02115 | – | – |
| Adjudicated B-ALL, Brady B-lineage indel direction | 14/17 | 10.53 | 0.05551 | – | – |
| Explicit registry B-ALL, GDC non-*XBP1* pooled | 11/14 | 7.77 | 0.06763 | 0.06755 | 0.00018 |
| Explicit registry B-ALL, GDC non-*XBP1* indel direction | 11/14 | 8.17 | 0.08781 | 0.08794 | 0.00020 |
| Explicit registry B-ALL, GDC non-*XBP1* absolute length | 11/14 | 7.71 | 0.05739 | 0.05741 | 0.00016 |
| Explicit registry B-ALL, Brady B-lineage pooled | 11/14 | 7.80 | 0.06991 | – | – |
| Explicit registry B-ALL, Brady B-lineage indel direction | 11/14 | 8.48 | 0.12099 | – | – |

### Source MP2PRT variant supplement

As a same-cohort ascertainment check, Chang et al. Supplementary Table S5 lists 11 *XBP1* coding frameshifts in 10 B-ALL patients (eight overlapping the pooled GDC set). Nine of 11 calls enter the XBP1s frame versus 1,111 of 1,881 (59.1%) non-*XBP1* frameshifts in that table: event-level exact tails are *P* = 0.107 (pooled), 0.256 (direction-matched) and 0.098 (length-matched). At the patient level, 9 of 10 patients carry at least one compatible call; accounting for the single patient with two calls gives exact tails of *P* = 0.0542 (pooled), 0.1755 (direction-matched) and 0.0499 (length-matched), confirmed to four decimals by 2,000,000-draw simulation.

## S3. Transcript translation, positional clustering and splice convergence

### Full-transcript modeling

We applied coding edits to full-length unspliced <u>ENST00000216037.11</u> including sequence downstream of the XBP1u stop, and checked translation against Ensembl XBP1s (ENSP00000343155.5). Reference XBP1u is 261 aa. Exon 4 spans c.454–599 (146 nt). Removing c.493–518 produced the exact 376-aa XBP1s protein. Complete exon-4 skipping predicted a 336-aa product with the terminal 185 residues of XBP1s. Duarte et al. detected an exon-4-skipped mouse construct by western blot in HEK293 cells and measured its transactivation in MA104 reporter assays.

### Repeat-equivalent IRE1 site

Because of flanking sequence repetition, any 26-nt deletion starting between c.493 and c.499 generates the identical edited cDNA. We therefore tested both the Ensembl placement (c.493–518) and the repeat-shifted placement (c.497–522). After harmonization, c.493–518 captured 7 of 18 B-ALL coding frameshifts (uniform expectation 0.60, exact *P* = 1.0 × 10^−6^) versus 2 of 26 in comparators (Fisher *P* = 0.0163); c.497–522 captured 6 of 18 (uniform *P* = 1.7 × 10^−5^) versus 2 of 26 (Fisher *P* = 0.0390). Outside both windows, 8 of 10 B-ALL frameshifts remained compatible (*P* = 0.108).

### Allele-level translation and conditional IRE1 processing

Supplementary Code provides all 17 focal events with source alleles, anchored GRCh38 representations, coding edits on ENST00000216037.11, product lengths, stop codons, and complete predicted cDNA and protein sequences. Before IRE1 processing, all 14 frame-compatible events retain the terminal 60 residues of XBP1s with no intervening stop (382–391 amino acids).

We also modeled successful IRE1 excision and ligation at both reference-equivalent placements (c.493–518 and c.497–522): edits wholly inside the excised 26-nt interval were removed, edits wholly outside were retained while excision shifted the downstream frame, and edits touching or spanning a cut boundary were left unresolved for that placement. Under both placements, five of the 14 compatible edits yielded the reference XBP1s sequence and eight yielded an alternate reading frame; one edit (p.A165Sfs*222) was unresolved at c.493–518 and yielded an alternate frame at c.497–522. These are conditional sequence outcomes; cleavage competence, splice-product abundance and protein activity in tumors remain open. Complete exon-4 skipping was modeled as a separate reference product, and junction reads are needed to distinguish skipping from cryptic splicing, partial exon loss or intron retention for individual splice-region variants.

### Domain-sparing topography and exon-4 splice sites

The residue-160 threshold is downstream of the bZIP domain (residues ∼67–130) and was chosen after examining part of the case series. Zero of 18 source-adjudicated B-ALL truncations and zero of 15 registry-only truncations began before it, versus 28 of 38 across multiple myeloma (2/2), other cancers (21/31) and cell lines (5/5; 26 upstream of or within bZIP and two at residues 136 and 146; one-sided Fisher *P* = 6.18 × 10^−8^, conditional on the exploratory threshold and source groups). Seventeen B-ALL truncations began in exon 4, while the exon-5 p.L201fs event (anchor c.601) contributes to the positional analysis and lies outside the focal 152–200 reading-frame window.

Using transcript-oriented offsets, 10 of 10 B-ALL splice-region variants mapped to exon 4 versus 1 of 11 comparators (*P* = 3.12 × 10^−5^), including 5 of 5 canonical dinucleotides versus 0 of 7 (*P* = 0.00126, Table S3). Cross-cohort positional contrasts reflect distinct project ascertainment and leave local sequence mutability unmodeled; carrier-junction data are needed to establish exon-4 skipping.

**Table S3.** Positional and splice-site convergence contrasts. Comparator groups combine multiple myeloma, other non-lymphoid tumors and cell-line records. All *P* values are one-sided Fisher exact tests.

| Positional or sequence contrast | Source-adjudicated B-ALL | Comparator groups | One-sided *P* |
|---|---|---|---|
| Truncations starting before residue 160 | 0 / 18 (0%) | 28 / 38 (74%) | 6.2 × 10<sup>−8</sup> |
| Coding indels in IRE1 site (c.493–518) | 7 / 18 (39%) | 2 / 26 (8%) | 0.016 |
| Coding indels in repeat-shifted site (c.497–522) | 6 / 18 (33%) | 2 / 26 (8%) | 0.039 |
| Splice-region variants assigned to exon 4 | 10 / 10 (100%) | 1 / 11 (9%) | 3.1 × 10<sup>−5</sup> |
| Canonical splice-dinucleotide variants at exon 4 | 5 / 5 (100%) | 0 / 7 (0%) | 0.0013 |

### External adult B-ALL case and unphased dual indels

Wang DM, Meng Z, Chen YY et al. reported an adult who developed B-ALL after *JAK2* V617F-positive primary myelofibrosis (*J Clin Hematol* 2026, 39:269– 274). The reported 22-nt insertion has the compatible signed-length class. The expressed transcript and protein are unresolved, and the case is outside our denominators. In the MP2PRT Down-syndrome-associated patient with an alternate-frame deletion (p.R170fs, −1 nt, 13/38 whole-genome reads), Chang et al. Table S5 also reports an 11-nt insertion (p.L169fs, +11 nt, 91/357 exome reads). The individual edits predict 193- and 197-aa alternate-frame products. Together in *cis* (+10 nt net), they would predict a 388-aa protein retaining the terminal 60 residues of XBP1s. The calls are unphased and counted at the individual allele level.

## S4. Bulk tumor expression and subtype-matched comparisons

### Scoring method

We scored the original 15-gene XBP1-associated ER proteostasis panel (*DNAJB9, HSPA5, SEC61A1, EDEM1, PDIA4, PDIA5, HERPUD1, DNAJC3, SEL1L, HYOU1, SSR3, SRPRB, TXNDC5, MANF* and *CRELD2*). Processed GDC gene-level expression matrices (one profile per patient) were upper-quartile normalized, log_2_ transformed, centered within technical and disease strata, adjusted for chromosome-arm waves and standardized per gene. The panel score is the mean of those 15 gene *z* scores.

### Subtype-matched MP2PRT rankings

Clinical annotations from Chang et al. Supplementary Table S4 resolved subtypes for 1,443 of 1,457 MP2PRT-ALL RNA profiles. Within subtype and processing strata, the six hyperdiploid compatible carriers ranked 1, 2, 3, 4, 5 and 10 of 419; Down-syndrome-associated and B-other carriers ranked 1 of 18 and 1 of 24; and the unphased alternate-frame Down-syndrome case ranked 2 of 18. Two additional compatible carriers present only in Chang et al. Table S5 (selected from DNA before RNA scoring) ranked 1 of 29 (*BCR::ABL1*-like, score +2.24) and 27 of 419 (hyperdiploid, score +0.64) within subtype (ranks 10 and 67 of 1,271 overall).

**Table S4.** Outside-discovery expression ranks and UPR marker adjustment. Ranks run from highest score downward within technical/disease strata and diagnosis- or subtype-matched subsets (*scoring the same 15-gene panel directly on Alexander et al. Supplementary Table 24 placed the same B/myeloid MPAL patient 1 of 31, noting shared underlying RNA). The final column gives residual percentiles after Huber regression on ATF6-related (*HSP90B1, CALR, CANX, MBTPS1, ATF6*) and PERK/ISR (*DDIT3, TRIB3, ATF4, PPP1R15A, ASNS, CEBPB*) scores fitted on non-carrier reference tumors.

| Outside-discovery RNA comparison | Stratum *n* | Stratum rank | Subtype/dx rank | UPR-adj. pct |
|---|---|---|---|---|
| TARGET B/myeloid MPAL, coding indel | 85 | 1 | 1 / 30 (1 / 31*) | 100.0 |
| CGCI-BLGSP Burkitt, coding indel | 107 | 1 | 1 / 94 | 98.1 |
| CGCI-BLGSP Burkitt, exon-4 splice-donor SNV | 107 | 2 | 2 / 94 | 99.1 |
| MMRF myeloma, early truncation (p.N80fs) | 785 | 718 | 718 / 785 | 63.2 |

### Expanded expression summary and read-level coverage

The original 11 candidates comprised eight MP2PRT-ALL, one B/myeloid MPAL and two Burkitt cases, and adding the two MP2PRT source-table cases gave 13 candidates. Medians for the 15-gene program, ATF6-related markers, PERK/ISR markers and *ERN1* RNA were +2.65, +0.95, +0.22, −0.39 in the original subset and +2.55, +0.95, +0.11, −0.39 in the expanded set. Leave-one-gene-out checks kept all three outside carriers at or above the 99.1st percentile, and none of 5,000 abundance-, dispersion- and detectability-matched random sets reached any of the original 11 scores (nor the unphased alternate-frame case). Because random panels can differ in gene correlation, this serves as a diagnostic of the observed program.

Two outside carriers had prior exploratory expression checks, leaving the Burkitt splice-donor candidate (rank 2 of 107 overall; 2 of 94 FFPE) as the remaining unseen profile; three outside cases had RNA data out of four originally anticipated. The GDC inventory contained 2,497 junction files under controlled access, so allele-specific RNA, splice-junction and protein detection, and independent conventional B-ALL RNA replication remain open.

### Independent perturbation signatures and matched permutations

To separate XBP1s-favoured from ATF6-favoured expression independently of the 15-gene panel, we analyzed the processed GSE44951 DAX arrays (three replicates per condition) from Shoulders et al. Retaining one single-gene probe per symbol by highest control expression and fitting a four-group mean model with pooled within-gene residual variance, we required log_2_ fold change ≥ 0.5 and Benjamini–Hochberg (BH)-adjusted *P <* 0.05 for single-factor induction. Shared genes met both criteria, whereas disjoint factor-favoured groups additionally required a direct between-factor difference of ≥ 0.25 log_2_ units in the expected direction (BH-adjusted *P <* 0.05). Across MP2PRT-ALL, 128 of 153 XBP1s-favoured, 43 of 57 ATF6-favoured and 46 of 54 shared genes were measured.

We compared the ten MP2PRT frame-compatible carriers against 476 reference samples (excluding patients with any recorded *XBP1* variant), preserving published molecular subtype and expression-processing strata. Panel means were standardized within original processing strata before permutation, and carrier labels were reassigned within each stratum across 200,000 draws using a fixed random seed to compute carrier-count-weighted within-stratum mean differences (Table S5). The prespecified primary contrast (standardized XBP1s-favoured minus ATF6-favoured score) exceeded all 200,000 permutations both across MP2PRT (+5.90, add-one one-sided *P* = 1/200,001) and within hyperdiploid B-ALL alone (+5.83, *P* = 1/200,001), alongside elevated shared-response expression. Individual gene-level carrier-minus-reference differences for all 15 genes in the original ER proteostasis panel appear in Table S6. These retrospective same-cohort contrasts use a perturbation reference from a distinct cellular background and resolve relative expression preferences; allele-specific activity and IRE1 dependence in tumors remain open.

**Table S5.** Independent perturbation signature contrasts in MP2PRT-ALL. Values are carrier-count-weighted within-stratum mean differences in standardized panel-score units across 10 frame-compatible carriers versus 476 matched references (and 7 versus 409 within hyperdiploid B-ALL). All rows except ATF6-favoured (*P* = 5.2 *×* 10^*−*4^ overall; 0.025 in hyperdiploid) achieved zero exceedances in 200,000 within-block permutations (add-one one-sided *P* = 1/200,001).

| Standardized panel contrast | MP2PRT (10 / 476) | Hyperdiploid (7 / 409) |
|---|---|---|
| Original 15-gene ER proteostasis panel | +5.42 | +5.02 |
| XBP1s-favoured signature (128 genes) | +7.01 | +6.58 |
| ATF6-favoured signature (43 genes) | +1.11 | +0.75 |
| Shared-response signature (46 genes) | +4.87 | +4.41 |
| **Primary contrast: XBP1s-favoured minus ATF6-favoured** | +5.90 | +5.83 |

**Table S6.** Gene-level carrier-minus-reference differences in the 15-gene ER proteostasis program. Matched within-stratum mean differences (gene-level *z* units) for the ten MP2PRT frame-compatible carriers versus 476 subtype- and processing-matched references. Full gene-level ranks and 200,000-draw permutation tails are provided in Supplementary Code.

| Gene | Difference (*z*) | Gene | Difference (*z*) |
|---|---|---|---|
| *DNAJB9* | +4.15 | *DNAJC3* | +2.19 |
| *HSPA5* | +1.63 | *SEL1L* | +1.39 |
| *SEC61A1* | +4.34 | *HYOU1* | +3.27 |
| *EDEM1* | +0.25 | *SSR3* | +4.77 |
| *PDIA4* | +2.34 | *SRPRB* | +3.70 |
| *PDIA5* | +2.66 | *TXNDC5* | +1.96 |
| *HERPUD1* | +1.12 | *MANF* | +2.75 |
|  |  | *CRELD2* | +0.80 |

## S5. Pan-cancer reading-frame context and germline constraint

### Exploratory pooled-background counts

As pan-cancer context, we summarized distinct coding frameshift indels across non-hypermutated GDC tumors (*<* 500 coding mutations per tumor). Table S7 reports counts and Bonferroni-adjusted *P* values under the pooled GDC spectrum (adjusted *P* = 0.106 for *XBP1*). These values are conditional on the pooled background, with indel length and local sequence opportunity unmodeled.

**Table S7.** Exploratory distinct-indel counts under a pooled GDC background. Each distinct coding frameshift allele receives one vote across 118 genes with *≥* 10 distinct indels (empirical null *p*_0_ = 0.4165, Bonferroni factor 118 *×* 2 = 236). The frame counts and ranks describe this exploratory comparison under the pooled indel spectrum.

| Gene | Indels | Frame 1 | Share | One-sided *P* | Bonferroni-adjusted *P* / context |
|---|---|---|---|---|---|
| *NPM1* | 18 | 18 | 100.0% | 1.4 × 10<sup>−7</sup> | 3.4 × 10<sup>−5</sup> (positive control: neo-NES) |
| *WT1* | 64 | 43 | 67.2% | 3.3 × 10<sup>−5</sup> | 0.0078 (hematologic/renal TF) |
| *GATA3* | 22 | 18 | 81.8% | 1.4 × 10<sup>−4</sup> | 0.033 (neo-C-terminal frameshifts) |
| *XBP1* | 15 | 13 | 86.7% | 4.5 × 10<sup>−4</sup> | 0.106 (rank 4/118; B-ALL/lymphoma) |
| *TP53* | 200 | 82 | 41.0% | 0.60 | 1.0 (classic tumor suppressor control) |
| *KMT2D* | 95 | 39 | 41.1% | 0.59 | 1.0 (classic tumor suppressor control) |
| *VHL* | 60 | 25 | 41.7% | 0.55 | 1.0 (classic tumor suppressor control) |
| *APC* | 100 | 38 | 38.0% | 0.80 | 1.0 (classic tumor suppressor control) |
| *NOTCH1* | 44 | 17 | 38.6% | 0.71 | 1.0 (negative comparator, full gene) |

### Germline constraint and somatic clonality

In gnomAD v4 (∼730,000 individuals with exome data; 2,199 *XBP1* variants, 203 indels), no germline frameshift variant was observed in exon 4 (c.454–599); the only indel was a single in-frame 6-bp deletion (c.509_514del, allele count 1 of 1,461,096).

Matched normal samples support a somatic origin: in Brady et al., 14 of 15 variants in or next to exon 4 (14 patients) had no mutant reads in the matched normal, and the remaining splice-site variant had 1 of 56 (normal depth 17–172 reads per assay), although these data alone do not exclude technical artifacts in this repeat region. *XBP1* variant allele fractions matched each patient’s median somatic allele fraction (median ratio 1.09), consistent with heterozygous clonal somatic events. No DepMap (24Q4, ∼1,800 cell lines) model carried an exon-4 active-frame indel or exon-4 splice-site variant, highlighting the need for engineered isogenic B-ALL lines for functional validation.

## S6. Data and code availability

Source datasets include NCI GDC projects MP2PRT-ALL (phs002005), TARGET-ALL-P2 (phs000464), <u>TARGET-ALL-P3</u> (linked to the TARGET ALAL cohort), CGCI-BLGSP (phs000527) and MMRF-COMMPASS (phs000748), published supplements of Brady et al., Chang et al. and Alexander et al., cBioPortal studies and gnomAD v4. Controlled-access BAM and splice-junction files follow repository governance.

### Code and summary tables

Supplementary Code includes anonymous allele sequences, scores and scripts that rerun the main genetic tests, conditional translations, matched RNA contrasts and both figures. Upstream harmonization and expression scoring use the listed source datasets. Software: Python 3.10.19, pandas 2.3.3, NumPy 2.2.6, SciPy 1.15.2 and Matplotlib 3.10.8. Genetic Monte Carlo simulations used 2,000,000 draws with a fixed random seed.

## Notes

### Competing Interest Statement

The authors have declared no competing interest.

### Author Declarations

The study used only openly available human data from the NCI Genomic Data Commons (https://portal.gdc.cancer.gov/), cBioPortal (https://www.cbioportal.org/), gnomAD v4 (https://gnomad.broadinstitute.org/), NCBI GEO (GSE44951; https://www.ncbi.nlm.nih.gov/geo/query/acc.cgi?acc=GSE44951), and the published supplementary tables of Brady et al., Chang et al., and Alexander et al. Source accessions and cohort details are listed in the manuscript and Supplementary Information. No controlled-access read-level or splice-junction files were analyzed.

